# Influenza Vaccine Effectiveness in California, October 2025 to May 2026

**DOI:** 10.64898/2026.11.30.26366627

**Authors:** Sophie Zhu, Joshua Quint, Tomás M. León, Nancy J. Li, Shantel Muldrew, Charsey Porse, Brendan Flannery, Sascha Ellington, Erin L. Murray, Darpun Sachdev, Kalyani McCullough, Robert Schechter

## Abstract

**Background:** Influenza vaccine effectiveness is assessed annually to determine protection against circulating viruses.

**Methods:** We assessed influenza vaccine effectiveness against laboratory confirmed influenza using linked immunization records and clinical laboratory reports among California residents with molecular or viral culture test results during October 1, 2025, to May 31, 2026. Odds ratios (OR) and 95% confidence intervals of influenza vaccination among persons with positive versus negative influenza tests were calculated. VE was then defined as (1 – adjusted OR) × 100 (%) using logistic regression, adjusting for patient age, race, ethnicity, week of specimen collection, and county of residence.

**Results:** During October 1, 2025, to May 31, 2026, 1,942,561 persons were tested for influenza and had results reported to the California Department of Public Health. Approximately 10% (191,576) were positive cases and 90% (1,750,985) were negative controls; 20% of cases were vaccinated against influenza compared with 28% of controls. VE against any influenza virus was 29%, including 28% against influenza A and 31% against influenza B. VE was highest in children aged 6 months to 17 years (38%). In children aged 2 to 17 years, live attenuated nasal influenza vaccine was 13% more effective against laboratory-confirmed influenza than standard dose inactivated vaccines. Among adults aged ≥18 years, recombinant influenza vaccine was 26% to 37% more effective than standard dose inactivated vaccines.

**Conclusions:** Assessing U.S. 2025–2026 seasonal influenza vaccine effectiveness using linked immunization and laboratory California state public health data allowed comparisons by influenza vaccine type and contributed evidence supporting influenza vaccine recommendations.

**Summary:** California public health surveillance and immunization information systems demonstrated evidence of protection provided by recommended influenza vaccines against laboratory-confirmed influenza during the 2025–2026 season.

## Introduction

The 2025–2026 influenza season in the Northern Hemisphere was characterized by widespread circulation of antigenically drifted influenza A(H3N2) subclade K virus, with early reports of increased influenza disease in the UK.^1,2^ In California, like other parts of the United States, the 2025–2026 influenza season was classified as moderate in severity.^3,4^ Annual influenza vaccination is recommended by the U.S. Centers for Disease Control and Prevention (CDC) to reduce the risk of influenza illness and associated complications.^5^ CDC recommends a licensed, age-appropriate influenza vaccine be given for people aged 6 months to 64 years, and preferentially recommends a higher dose or adjuvanted influenza vaccine for people aged 65 years and older.^5^ Assessing effectiveness of influenza vaccines annually provides important information for public health.^6^ Relative vaccine effectiveness of influenza vaccine types informed the preferential influenza vaccine recommendation for older adults.^7^

Since 2020, data modernization initiatives by the California Department of Public Health (CDPH) have streamlined electronic disease reporting and integration across program data systems to strengthen California’s ability to rapidly detect and respond to public health threats.^8^ Since the 2023–2024 influenza season, CDPH has used linked clinical laboratory reporting data collected for public health surveillance with individual influenza vaccination records to estimate the effectiveness of seasonal influenza vaccination against laboratory-confirmed influenza.^9-11^ During the 2025–2026 influenza season, we extended previous analyses of influenza type- and product-specific effectiveness against laboratory-confirmed influenza by age groups for which specific influenza vaccine types are indicated.

## Methods

### Data sources

In 2019, CDPH implemented mandatory reporting of positive influenza laboratory test results conducted by clinical and diagnostic laboratories in California to the state health department. Since June 2023, negative influenza laboratory test results have also been electronically submitted to CDPH. Laboratory results are transmitted according to health level 7 (HL7) message standards. Influenza diagnostic tests included polymerase chain reaction and viral culture results. Influenza laboratory test results were not linked to laboratory reports of positive SARS-CoV-2 test results.

For this analysis, electronic laboratory reports (ELRs) for influenza were extracted from the Surveillance and Public Health Information Reporting and Exchange (SaPHIRE), the state’s web-based electronic laboratory submission system, for all persons aged 6 months and older with influenza diagnostic tests performed during October 1, 2025, to May 31, 2026. Extracted data included patient identifiers (e.g., date of birth, name, and county of residence), patient demographics (including race and ethnicity), respiratory specimen collection date, facility name, laboratory identification number, influenza diagnostic test type and result (influenza A, B, or influenza negative) and influenza A subtype (H1N1pdm09, H3N2) if reported; patient clinical information and indication for testing were not captured. Patient ethnicity was categorized as Hispanic or Latino, not Hispanic or Latino, or unknown ethnicity. Race was categorized as American Indian or Alaska Native, Asian, Black or African American, Native Hawaiian or Pacific Islander, White, other race, or unknown race. Patient ethnicity and race were categorized as unknown if missing in SaPHIRE.

Records of influenza vaccinations administered by immunization providers in California are electronically submitted to the California Immunization Registry (CAIR). Influenza vaccine product, vaccination date and personal identifiers for individual matching (date of birth, name, and county of residence) were extracted from CAIR. Based on product information, influenza vaccine types were classified as egg-based standard-dose inactivated influenza vaccine (IIV-SD), cell culture-based IIV (ccIIV), live-attenuated influenza vaccine (LAIV), recombinant influenza vaccine (RIV), egg-based high-dose IIV (IIV-HD), and egg-based standard dose IIV with MF59 adjuvant (aIIV).^12^ RIV, IIV-HD and aIIV were all preferentially recommended for ages ≥65 years. Individuals were considered vaccinated if they had ≥1 dose of any 2025–2026 influenza vaccine received ≥14 days before respiratory specimen collection date during August 1, 2025, to May 31, 2026. Individuals who were vaccinated 0 to 13 days before specimen collection date of their associated test result were considered partially vaccinated and excluded from analysis. Individuals without record of 2025–2026 influenza vaccination in CAIR and those with date of influenza vaccination after specimen collection date who were vaccinated after their test result were considered unvaccinated.

Influenza test results and influenza vaccination records were probabilistically linked with exact match on date of birth and fuzzy match using Jaro-Winkler similarity with a 95% cutoff on first name, last name, and county of residence.13 These fields were more than 99% complete for both SaPHIRE ELR and CAIR data. All individually-linked vaccination records in CAIR included date of influenza vaccination and vaccine product or type.

### Statistical Analysis

We estimated 2025–2026 influenza vaccine effectiveness against laboratory-confirmed influenza in California using a case-control design, as previously described.^10,11^ Cases were California residents with ≥1 positive influenza diagnostic tests performed during October 1, 2025, through May 31, 2026. Controls were residents with only negative influenza diagnostic test results during the same period. The earliest positive test was selected for influenza cases and earliest negative test was selected for negative controls.

Associations between laboratory-confirmed influenza and 2025 to 2026 influenza vaccination were assessed by comparing odds of vaccination among laboratory-confirmed positive cases with negative controls. Adjusted odds ratios (aOR) and 95% CIs were calculated using mixed-effects logistic regression models using a priori epidemiological confounders: age in years as a natural cubic spline (with 5 knots and 4 degrees of freedom), race, and ethnicity as fixed effects, and county of residence and specimen week as random effects. Estimated VE was defined as 100 × (1 – aOR), expressed as a percent. Influenza VE and 95% CIs were estimated in stratified models by age category, influenza virus type (A or B) and influenza A subtype (H1N1pdm09 or H3N2).

To estimate relative vaccine effectiveness (rVE) by influenza vaccine type, we calculated aOR using mixed-effects logistic regression of laboratory-confirmed influenza among individuals with documented receipt of one 2025–2026 vaccine product or type compared with odds of influenza among recipients of IIV-SD as the referent vaccine type. We calculated rVE and 95% CIs as 100 x (1-aOR) by vaccine type and age groups for which specific vaccine types were indicated (i.e. ccIIV and LAIV compared to IIV-SD in pediatric age groups from 6 months or 2 to 17 years; ccIIV and RIV for ages 9 to 64 years; IIV-HD, aIIV, and RIV versus IIV-SD among persons aged ≥65 years).12 We considered rVE estimates with 95% CIs that did not cross zero as statistically significant. All analyses were conducted using R software version 4.5.0 (R Project for Statistical Computing).

This activity was reviewed by CDPH and the US Centers for Disease Control and Prevention (CDC), deemed non-research public health surveillance, and was conducted consistent with applicable federal law and CDC policy (see e.g., 45 C.F.R. §46).

## Results

From October 1, 2025, to May 31, 2026, a total of 1,942,561 persons with influenza laboratory test results reported to CDPH were included in the analyses. Of these, 157,739 (8%) were influenza A (4,551 [3%] (H1N1)pdm09, 12,121 [8%] (H3N2) and 141,067 [89%] unsubtyped), 33,837 (2%) were influenza B and 1,750,985 (90%) were influenza negative. Of 4,551 influenza A(H1N1)pdm09 positives, 17% (773) were vaccinated; 18% (2,170) of 12,121 A(H3N2) positives were vaccinated. Rolling 7-day weekly average influenza positivity ranged from 0.8% to 21.9% during the analysis period (Figure 1). Influenza-positive case patients were younger than influenza-negative controls (median ages, 20 versus 46 years, respectively), less likely to be white (35% cases versus 42% controls) and more likely to be Hispanic or Latino (33% cases versus 27% controls) (Table 1).

**Table 1.**
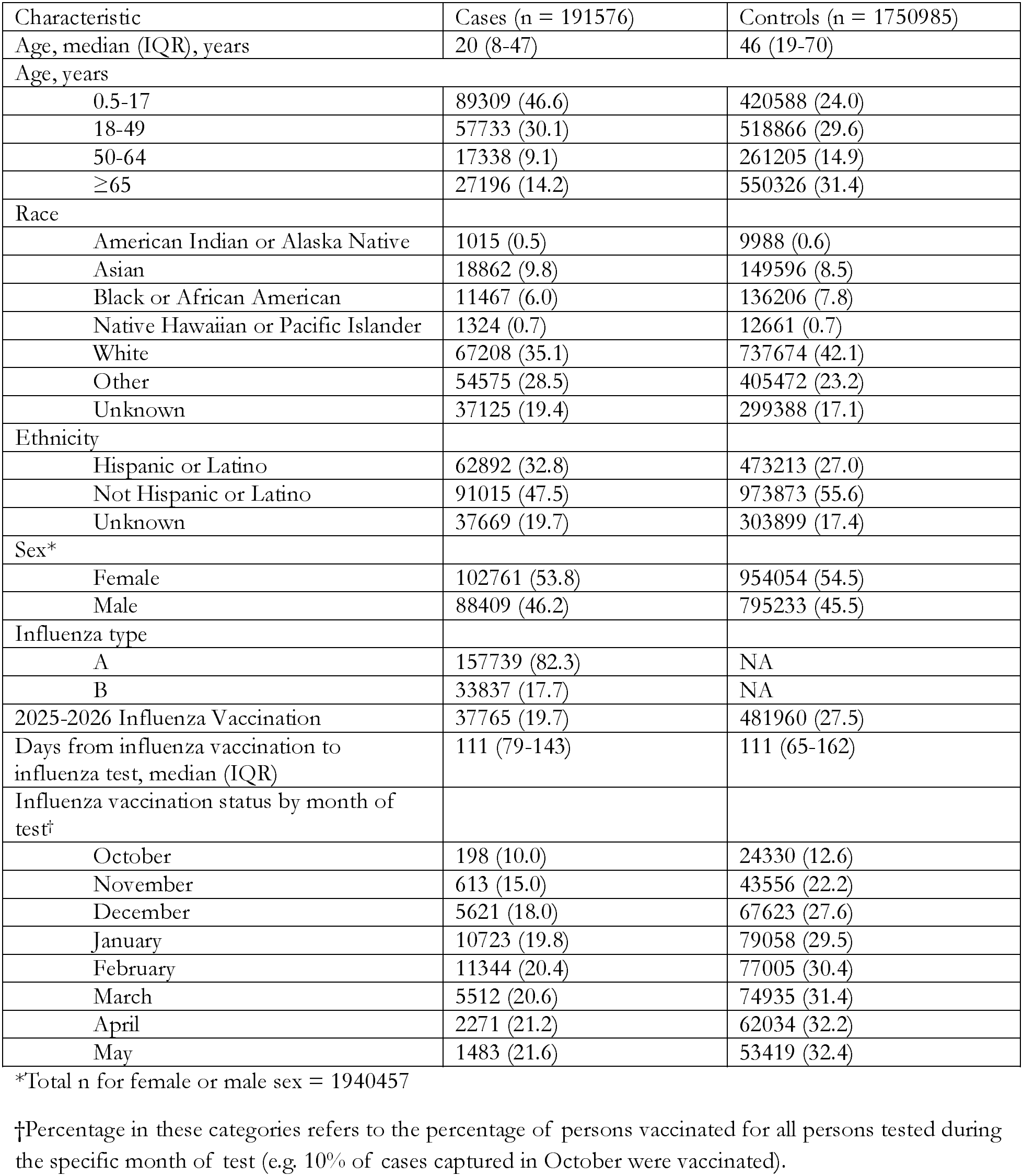
Characteristics of Case and Control Individuals by Laboratory-Confirmed Influenza and Vaccination Status in California, October 2025 to May 2026.

| Characteristic | Cases (n = 191576) | Controls (n = 1750985) |
|---|---|---|
| Age, median (IQR), years | 20 (8-47) | 46 (19-70) |
| Age, years |  |  |
| 0.5-17 | 89309 (46.6) | 420588 (24.0) |
| 18-49 | 57733 (30.1) | 518866 (29.6) |
| 50-64 | 17338 (9.1) | 261205 (14.9) |
| ≥65 | 27196 (14.2) | 550326 (31.4) |
| Race |  |  |
| American Indian or Alaska Native | 1015 (0.5) | 9988 (0.6) |
| Asian | 18862 (9.8) | 149596 (8.5) |
| Black or African American | 11467 (6.0) | 136206 (7.8) |
| Native Hawaiian or Pacific Islander | 1324 (0.7) | 12661 (0.7) |
| White | 67208 (35.1) | 737674 (42.1) |
| Other | 54575 (28.5) | 405472 (23.2) |
| Unknown | 37125 (19.4) | 299388 (17.1) |
| Ethnicity |  |  |
| Hispanic or Latino | 62892 (32.8) | 473213 (27.0) |
| Not Hispanic or Latino | 91015 (47.5) | 973873 (55.6) |
| Unknown | 37669 (19.7) | 303899 (17.4) |
| Sex* |  |  |
| Female | 102761 (53.8) | 954054 (54.5) |
| Male | 88409 (46.2) | 795233 (45.5) |
| Influenza type |  |  |
| A | 157739 (82.3) | NA |
| B | 33837 (17.7) | NA |
| 2025-2026 Influenza Vaccination | 37765 (19.7) | 481960 (27.5) |
| Days from influenza vaccination to influenza test, median (IQR) | 111 (79-143) | 111 (65-162) |
| Influenza vaccination status by month of test<sup>†</sup> |  |  |
| October | 198 (10.0) | 24330 (12.6) |
| November | 613 (15.0) | 43556 (22.2) |
| December | 5621 (18.0) | 67623 (27.6) |
| January | 10723 (19.8) | 79058 (29.5) |
| February | 11344 (20.4) | 77005 (30.4) |
| March | 5512 (20.6) | 74935 (31.4) |
| April | 2271 (21.2) | 62034 (32.2) |
| May | 1483 (21.6) | 53419 (32.4) |

\*Total n for female or male sex = 1940457
†Percentage in these categories refers to the percentage of persons vaccinated for all persons tested during the specific month of test (e.g. 10% of cases captured in October were vaccinated).

**Figure 1.**
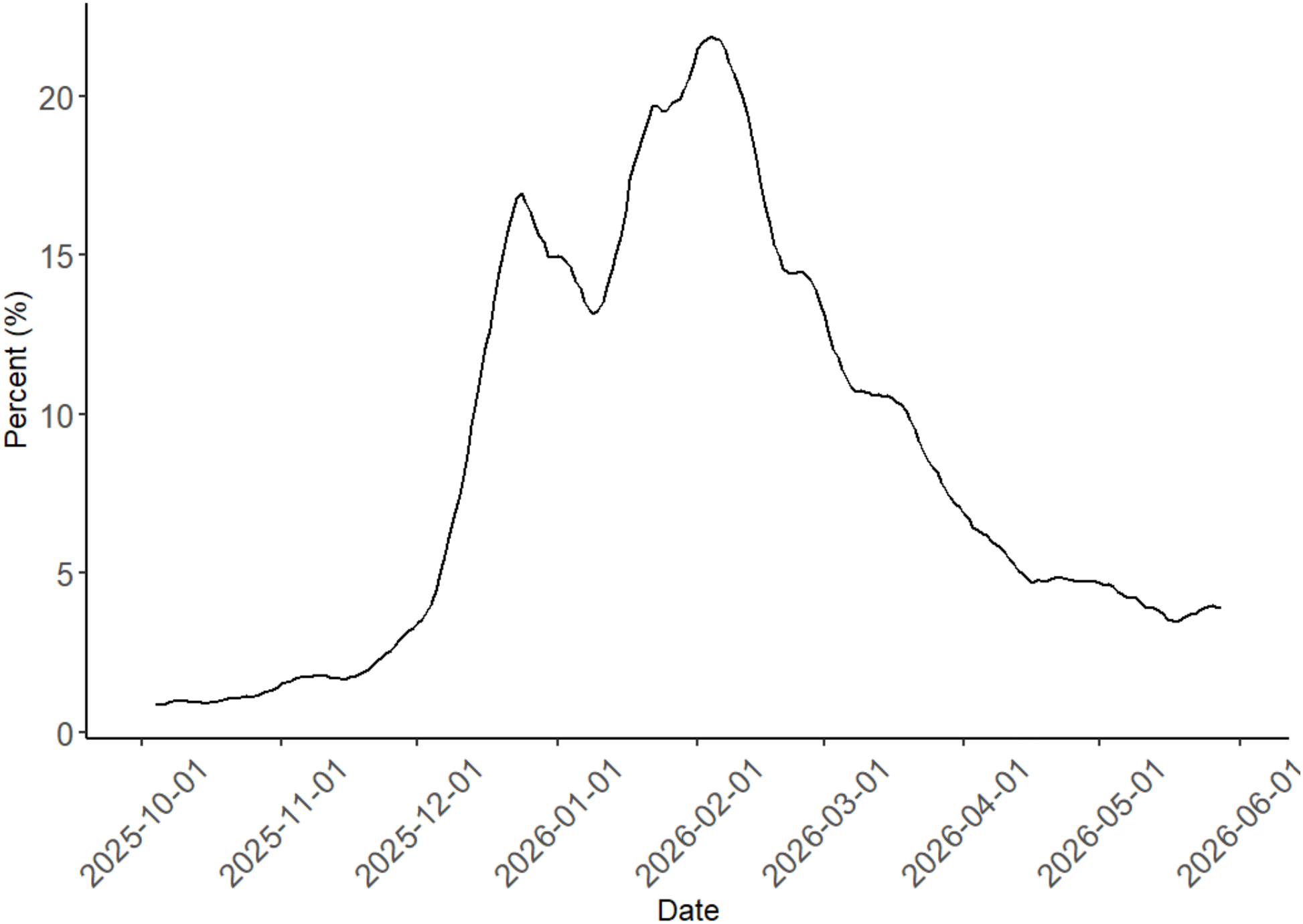
7-Day Rolling Weekly Average Influenza Test Positivity from Clinical Specimens of Persons Included in California Estimated Influenza Vaccine Effectiveness Analysis, October 2025 to May 2026

Overall, 481,960 (27.5%) influenza test-negative controls and 37,765 (19.7%) influenza case patients had immunization record of 2025–2026 influenza vaccine ≥14 days before respiratory specimen collection date. Among influenza case patients, 31,592 (20%) influenza A, 773 (17%) A(H1N1)pdm09, 2,170 (18%) A(H3N2) and 6,173 [18%] influenza B case patients were vaccinated. Among 109,055 vaccinated children aged 0.5 to 17 years, 93,874 (86%) received egg-based IIV-SD and 10,575 (10%) received ccIIV (Table 2). Of 91,345 vaccinated adults aged 18–49 years, 4,389 (5%) received RIV, 18,697 (20%) received ccIIV, and 66,616 (73%) received IIV-SD; similarly, of 72,203 vaccinated 50–64 year old adults, 12,823 (18%) received RIV, 9,004 (13%) received ccIIV, and 49,312 (68%) received IIV-SD. Most vaccinated adults aged 65 years or older (228,507/247,122; 92%) received high-dose (162,516), recombinant (6,010), or adjuvanted inactivated (59,981) influenza vaccine, options preferentially recommended for this age group.12

**Table 2.** Influenza Vaccine Type by Influenza Result and Age Group, October 2025 to May 2026.

|  | Influenza positive |  | Influenza negative |  |
| Age group | Total | Vaccinated no. (%) | Total | Vaccinated no. (%) |
|---|---|---|---|---|
| Overall | 191576 | 37765 (20) | 1750985 | 481960 (28) |
| 0.5-17 years | 89309 | 15702 (18) | 420588 | 93353 (22) |
| ccIIV | – | 1737* (11) | – | 8838* (9) |
| IIV-SD | – | 13283* (85) | – | 80591* (86) |
| 2–17 years† | 80317 | 14329 (18) | 322031 | 70959 (22) |
| LAIV | – | 429* (3) | – | 2610* (4) |
| ccIIV | – | 1655* (12) | – | 7407* (10) |
| IIV-SD | – | 12004* (84) | – | 59810* (84) |
| 9-64 years | 115717 | 19206 (17) | 912540 | 179109 (20) |
| RIV | – | 896* (5) | – | 16845* (9) |
| ccIIV | – | 2693* (14) | – | 29699* (17) |
| IIV-SD | – | 15138* (79) | – | 128754* (72) |
| 18–49 years | 57733 | 7468 (13) | 518866 | 83877 (16) |
| RIV | – | 238* (3) | – | 4151* (5) |
| ccIIV | – | 1299* (17) | – | 17398* (21) |
| IIV-SD | – | 5786* (77) | – | 60830* (73) |
| 50–64 years | 17338 | 3933 (23) | 261205 | 68270 (26) |
| RIV | – | 542* (14) | – | 12281* (18) |
| ccIIV | – | 374* (10) | – | 8630* (13) |
| IIV-SD | – | 2957* (75) | – | 46355* (68) |
| ≥65 years<sup>§</sup> | 27196 | 10662 (39) | 550326 | 236460 (43) |
| IIV-HD | – | 7026* (66) | – | 155490* (66) |
| RIV | – | 222* (2) | – | 5788* (2) |
| aIIV | – | 2499* (23) | – | 57482*(24) |
| IIV-SD | – | 915* (9) | – | 17700* (8) |

\*Calculated as percentage of persons vaccinated (column %).
† Children aged <2 years are not eligible for LAIV and were not included in this analysis. All vaccine types were compared with IIV-SD as the referent group.
<sup>§</sup> Adults aged ≥65 years are preferentially recommended to receive IIV-HD, RIV, or aIIV (https://dx.doi.org/10.15585/mmwr.mm7432a2 and https://www.cdc.gov/flu/hcp/vax-summary/seasonal-influenza-vaccines.html)
Note: Only vaccine types included in each rVE comparison are displayed and therefore product rows may not sum to the vaccinated total.

### VE

Overall estimated VE against any influenza virus type was 29% (95% CI, 28–30%). VE against influenza A was 28% (95% CI, 27–29%) and 31% (95% CI, 29–33%) against influenza B (Figure 2). Among the subset of influenza A-positive tests with virus subtype information (compared to all influenza-negative controls), estimated VE was 46% (95% CI, 42–50%) against A(H1N1)pdm09 and 37% (95% CI, 34–40%) against A(H3N2). VE against any influenza virus was 38% (95% CI, 36–39%) in children aged 6 months to 17 years, 29% (95% CI, 27–31%) in adults aged 18 to 49 years, 25% (95% CI, 23–28%) among adults aged 50 to 64 years, and 19% (95% CI, 17–21%) among adults aged 65 years or older. VE point estimates for influenza A decreased with increasing age (Figure 2).

**Figure 2.**
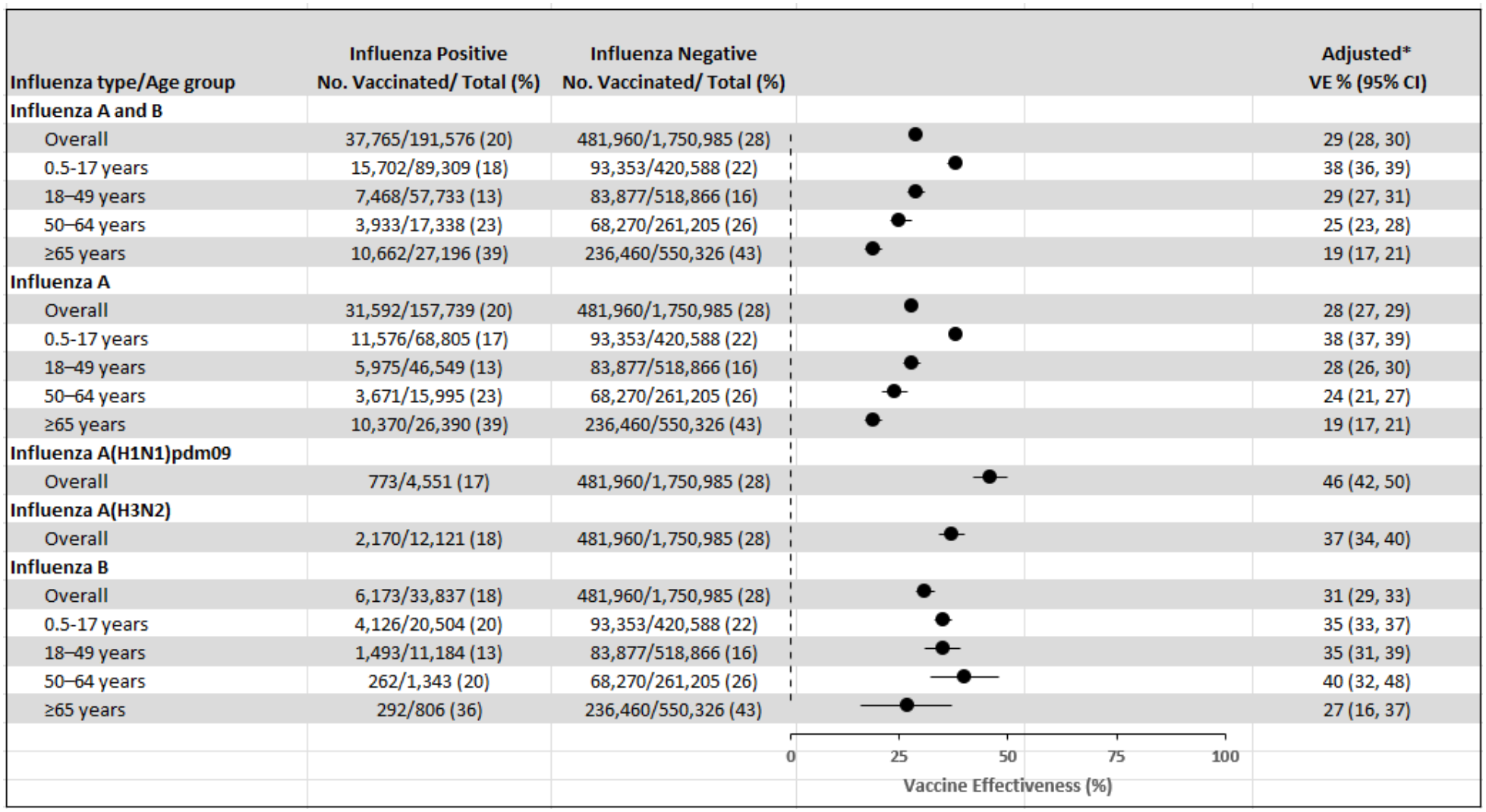
Estimated Influenza Vaccine Effectiveness (VE) Against Laboratory-Confirmed Influenza by Age and Influenza Type Using Case-Control Method in California, October 2025 to May 2026

In each age group for which multiple influenza vaccine types are indicated, we compared VE by vaccine type or product relative to IIV-SD. Among children and adolescents aged 6 months to 17 years, relative effectiveness of cell-based IIV versus IIV-SD against laboratory-confirmed influenza was not statistically significant (rVE, 2%; 95% CI, -4–7%). Among children aged 2–17 years, LAIV was 13% (95% CI, 3–22%) more effective compared to IIV-SD (Figure 3). In all ages 9 to 64 years, ccIIV was 23% (95% CI, 17–28%) more effective and RIV was 30% (95% CI, 24–35%) more effective than IIV-SD: among ages 18–49 and 50– 64 years, respectively, ccIIV was 20% (95% CI, 15–25%) and 33% (95% CI, 25–40%) more effective, and RIV was 37% (95% CI, 28–45%) and 29% (95% CI, 22–36%) more effective than IIV-SD. Among adults aged ≥65 years, RIV was 26% (95% CI, 13–36%) more effective, adjuvanted vaccine was 12% (95% CI, 4– 18%) more effective, and high-dose vaccine was 8% (95% CI, 1–14%) more effective than IIV-SD.

**Figure 3.**
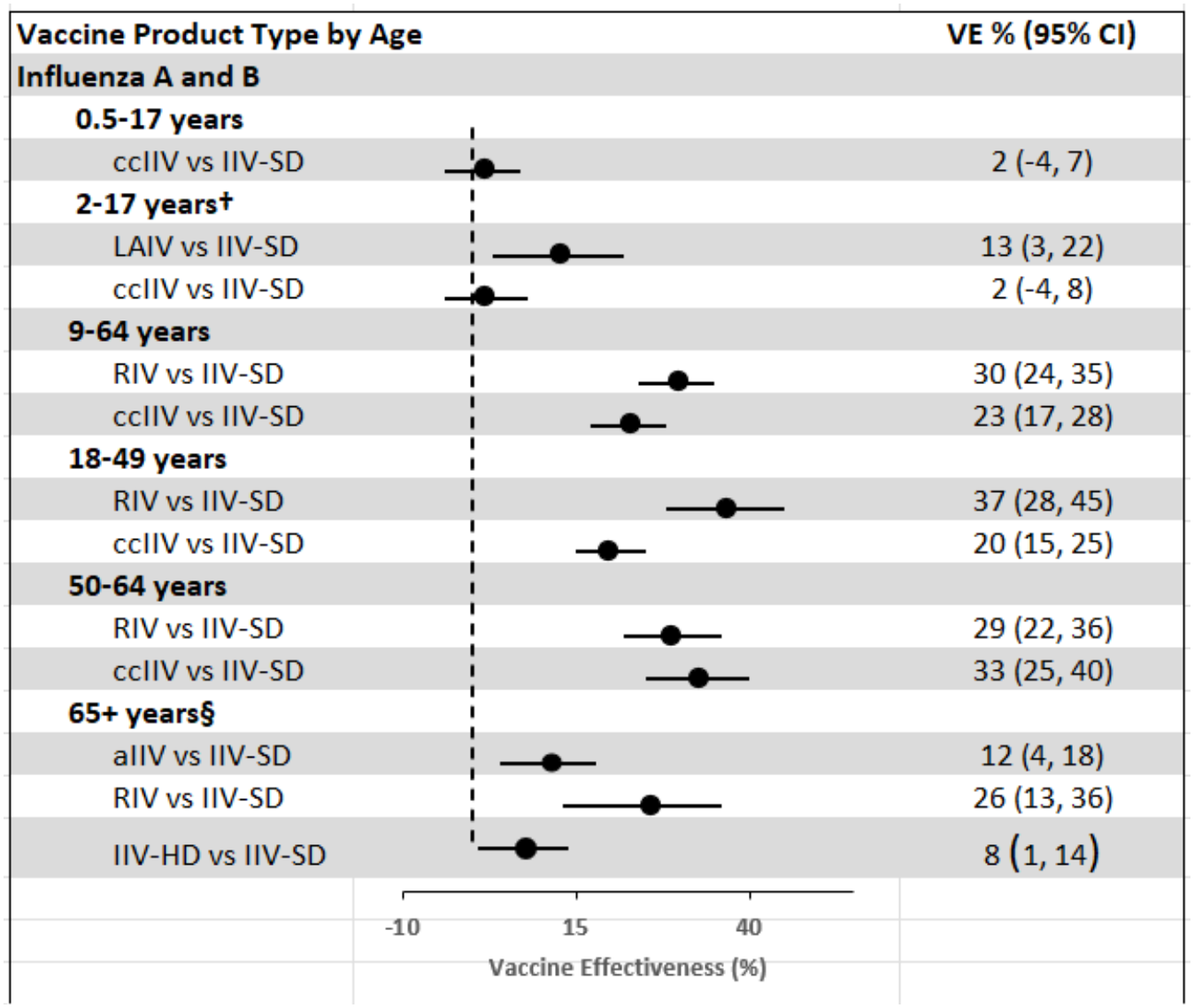
Relative Influenza Vaccine Effectiveness (VE) Against Laboratory-Confirmed Influenza by Age and Vaccine Type Using Case-Control Method in California, October 2025 to May 2026 Abbreviations: aIIV = adjuvanted inactivated influenza vaccine; ccIIV = cell culture inactivated influenza vaccine; IIV-HD = inactivated influenza vaccine, high dose; IIV-SD = inactivated influenza vaccine, standard dose; LAIV = live attenuated influenza vaccine; RIV = recombinant influenza vaccine. † Children aged <2 years are not eligible for LAIV and were not included in this analysis. All vaccine types were compared with IIV-SD as the referent group. § Adults aged ≥65 years are preferentially recommended to receive IIV-HD, RIV, or aIIV (https://dx.doi.org/10.15585/mmwr.mm7432a2 and https://www.cdc.gov/flu/hcp/vax-summary/seasonal-influenza-vaccines.html)

## Discussion

We found that influenza vaccination was protective against influenza during this moderate severity 2025–26 influenza season with national predominance of antigenically-drifted influenza A(H3N2) viruses.14 VE estimates against any influenza ranged from 19% for adults aged 65 and older to 38% for children 6 months to 17 years. VE estimates were similar to overall and age specific VE seen among persons with influenza-associated emergency department or urgent care encounters and hospitalizations nationally in the United States, and for adults in the United Kingdom in interim analyses.^1,14^ Our estimates are notably lower than results seen in a cross European analysis, where enrollment was limited to patients with emergency department visits and hospitalizations;^15^ the data systems in our analyses likely represent patients with a broader spectrum of symptom severity for influenza.

A total of 16,672 influenza A samples were subtyped by California state or local public health laboratories. From prior internal analyses, samples that are subtyped are more likely to be prescreened and are preferentially sourced from hospitalized and intensive care unit (ICU) patients with more severe disease. Thus, it is important to recognize that subtype specific VE might differ from the entire tested population by severity of disease. With that in mind, VE was moderate for both influenza A(H1N1)pdm09 (VE=46%) and influenza A(H3N2) (VE=37%).

This analysis extends previous comparisons for five influenza vaccine types for which there was adequate uptake in California among age groups for which specific vaccines are licensed and recommended; relative effectiveness of each vaccine type was compared against any egg-based standard dose inactivated influenza vaccine. Among children 2–17 years, LAIV was 13% more effective than IIV-SD with only 3.6% of vaccinated children in that age group with influenza diagnostic testing and matched immunization records having received LAIV. In contrast, cell-based vaccine accounted for 10% of vaccinations among children and adolescents aged 6 months–17 years, with similar effectiveness to egg-based IIV-SD. Among adults aged 18– 64 years, cell-based vaccine was consistently more protective than egg-based standard dose vaccines. Prior studies using a prospective test-negative design and electronic health record databases have not consistently demonstrated higher effectiveness for cell-based compared with egg-based standard-dose vaccines against laboratory confirmed influenza.^16, 17^ A systematic review and meta-analysis identified one study that reported ccIIV to be more effective at reducing medical encounters compared to standard dose egg-based vaccines.18 The finding that recombinant vaccine was 26% more protective among adults aged ≥65 years than IIV-SD, compared with 12% and 8% rVE for adjuvanted or high-dose vaccine, respectively, is notable because any of the higher dose or adjuvanted vaccines are preferentially recommended over IIV-SD. Both adjuvanted and high-dose vaccines (as well as egg-based IIV-SD) are produced in eggs, which may select for mutations that change the antigenicity of the vaccine components, while hemagglutinin in RIV is produced in insect cells and does not contain egg-adapted mutations. However, higher effectiveness of RIV against influenza A was surprising in a season with predominant circulation of antigenically drifted A(H3N2) viruses. These results suggest that non-egg-adapted, cell-derived vaccines provided better protection among adults than egg-based influenza vaccines against laboratory-confirmed influenza caused by antigenically drifted A(H3N2) viruses.

High-dose, adjuvanted, or recombinant influenza vaccines are preferentially recommended for adults aged 65 years or older.^5, 12^ Preferentially recommended vaccines were 8% to 26% more effective than standard vaccines at preventing illness. Recombinant vaccines had the highest relative effectiveness at 26%, but only 6,010 (2%) vaccinated older adults had received RIV during the 2025–26 season. Additionally, CI for rVE estimates overlapped and it is not clear that RIV was necessarily the most protective vaccine in this age group. Further evidence of relative benefit of recombinant and adjuvanted influenza vaccines in older adults across multiple seasons could help inform future influenza recommendations and vaccine updates. Regular evaluation of influenza vaccine type VEs is important, especially when antigenically drifted circulating viruses are circulating.

### Limitations

This analysis has several limitations. First, influenza test results and vaccination data might be incomplete and can bias VE. However, during the 2025–26 season, data from additional jurisdictions (Los Angeles and San Diego County) were made available through the switch to SaPHIRE, which increased the generalizability and representativeness of our results across California compared to prior seasons. Second, patient symptoms, clinical setting, clinical outcomes, indication for influenza testing, and underlying conditions were not available to ensure comparability between case and control individuals or to distinguish between fatal and non-fatal cases. Third, influenza subtyping is not necessarily representative of the entire tested population and might represent samples that test positive and are preselected for further subtyping or otherwise differ in selection from non-subtyped samples. Samples that are subtyped are more likely to be prescreened and are preferentially sourced from hospitalized and ICU patients with more severe disease. Given that 94% (742/786) of sequenced influenza A(H3N2) viruses in California were subclade K,^19^ vaccines were likely protective against this subclade. Fourth, full vaccination status of 2 doses in the first influenza season for children aged 6 months–8 years was not verified, leading to potential misclassification of children with incomplete influenza vaccination. Fifth, among adults 65 years and older, those receiving a non-preferred IIV-SD vaccine could differ in health status and age than those receiving preferred vaccines. Finally, other sources of confounding such as prior season influenza vaccination, preexisting conditions, and health-seeking behavior were not controlled for and could lead to over or underestimation of VE.

## Conclusions

Electronic laboratory reporting of positive and negative influenza results paired with comprehensive data on vaccination in California provided evidence of influenza vaccination benefits against laboratory-confirmed influenza during the 2025–26 influenza season and proved useful for comparisons between influenza vaccine types or products indicated for different ages. Linked public health information systems can provide timely influenza VE estimates during influenza seasons to help inform future influenza vaccination recommendations.

## Data Availability

Data are not available for secondary analysis.

## Acknowledgements

We thank and acknowledge the contributions of California local health departments, clinicians, and laboratories for collecting and reporting the data used in this analysis. We also thank California Department of Public Health staff (Monica Sun, Cora Hoover), San Francisco Department of Public Health staff (Seema Jain), and National Center for Immunization and Respiratory Diseases staff (Jessie Chung) for their input.

## AI Use

The authors used artificial intelligence (AI) to verify numbers in tables, figures, and text. References were also verified using AI.

## Author contributions

S. Z. conceptualized and designed the analysis, drafted the initial manuscript, carried out the analyses, and critically reviewed and revised the manuscript. R.S. and E. L. M. conceptualized and designed the analysis, coordinated and supervised data collection, and critically reviewed and revised the manuscript. J. Q., T. M. L., S.E., C. P., D.S., K. M., N.L., and B. F. provided feedback on analytic plan, critically reviewed, and revised the manuscript. S.M. processed the data, critically reviewed, and revised the manuscript. All authors approved the final manuscript as submitted and agree to be accountable for all aspects of the work.

## Disclaimer

The findings and conclusions of this article are those of the authors and do not necessarily represent the official position of the California Health and Human Services Agency, the California Department of Public Health, or the Centers for Disease Control and Prevention.

